# Association of Metabolic and Inflammatory Biomarkers with Kidney Function in Older Adults: A Cross-Sectional Population-Based Study

**DOI:** 10.64898/2026.12.04.26369639

**Authors:** Shalini Choudhary, Luca Verroest, Jari Jokelainen, Juha Auvinen, Kari A. Mäkelä, Mari Hämälainen, Olli Kampman, Marjo-Riitta Järvelin, Sirkka Keinänen- Kiukaanniemi, Karl-Heinz Herzig

## Abstract

**Background:** Obesity, adipokines, and inflammation are linked to declining kidney function, but their independent associations with estimated glomerular filtration rate (eGFR) in older adults remain unclear.

**Objective:** To examine the associations of anthropometric, metabolic, adipokine and inflammatory biomarkers with eGFR, overall and by sex.

**Methods:** We analysed cross-sectional data from 528 older adults aged approximately 69 years (225 men, 303 women) from the Oulu Cohort 1945. eGFR was calculated using the Chronic Kidney Disease Epidemiology Collaboration (CKD-EPI) 2021 creatinine equation. Associations with 14 biomarkers were assessed using Spearman correlations and linear regression adjusted for hypertension, type 2 diabetes, body mass index (BMI), smoking, alcohol use and sex, with false discovery rate correction.

**Results:** Neither BMI nor waist circumference correlated with eGFR. In fully adjusted models, each standard deviation increase in log-transformed resistin corresponded to 3.70 mL/min/1.73 m^2^ lower eGFR (q < 0.001). Similar inverse associations were observed for leptin (β = −3.22), interleukin-1 receptor antagonist (IL-1ra) (β = −2.66), progranulin (β = −1.82), YKL-40 (β =−1.53), and interleukin-8 (β = −1.56), whereas adiponectin was positively associated (β = 1.43; all q < 0.05). Estimates were similar by sex; no measure of glucose metabolism was associated with eGFR. Associations with resistin, leptin, IL-1ra and progranulin persisted after excluding participants with BMI ≥ 30 kg/m^2^.

**Conclusion:** In this cross-sectional study, higher resistin, leptin, IL-1ra and progranulin were associated with lower eGFR independent of obesity, suggesting that adipokine and inflammatory markers may be more closely linked to kidney function than general adiposity.

**Key Points:**

- Several adipokine and inflammatory markers were associated with lower estimated glomerular filtration rate (eGFR) in adults aged around 69 years, independent of obesity.
- Higher circulating resistin showed the strongest association with lower eGFR in older adults, independent of obesity and other cardiometabolic risk factors.
- BMI and waist circumference were not associated with eGFR, suggesting that adipokine and inflammatory markers may better reflect kidney function than general adiposity.
- Adipokine and inflammatory markers may complement anthropometric measures when assessing kidney health in older people, but longitudinal studies are needed.

## Introduction

Chronic kidney disease (CKD) is a major public health problem particularly among ageing populations, affecting >10% of the global population and is associated with increased cardiovascular morbidity and mortality [1]. Ageing is associated with increased oxidative stress, inflammation and progressive structural and functional changes in multiple organ systems, including the kidneys [2]. Renal ageing is characterised by nephron loss, reduced renal blood flow, and declining glomerular filtration rate (GFR), which collectively contribute to decreased kidney function over time [3]. Renal function is assessed directly by clearance of marker molecules (e.g. inulin; measured GFR) or indirectly from creatinine or cystatin C (estimated GFR, eGFR). In adults, an eGFR of 90 mL/min/1.73m^2^ or more is considered normal. eGFR declines with age; in people aged 60–69 years the average eGFR range is between 75 and 90 mL/min/1.73 m^2^, which reflects a normal, age-adjusted level of kidney function [4]. Previous studies have demonstrated that GFR declines steadily after the age of 35 [2] from 0.4 to 2.6 mL/min annually [5].

Obesity is an important and modifiable risk factor for impaired kidney function. It contributes to renal damage through multiple mechanisms, including glomerular hyperfiltration, increased intraglomerular pressure, chronic inflammation, oxidative stress, and dysregulation of adipokines [6,7]. In addition to indirect effects mediated through hypertension and diabetes, obesity may directly influence kidney structure and function [8]. Epidemiological data suggest that increasing body mass index (BMI) is associated with a higher risk of reduced eGFR and CKD [9,10]. A meta-analysis reported that each 1 kg/m^2^ increase in BMI is associated with approximately a 2% increase in the risk of reduced kidney function [9]. However, the relationship between obesity and kidney function in older adults remains incompletely understood [11].

Recently, the role of metabolic and inflammatory pathways has been emphasised in the development and progression of kidney disease. Adipokines such as leptin, adiponectin, and resistin, along with inflammatory markers including interleukins and cytokines, have been implicated in both obesity-related metabolic dysfunction and renal impairment [12]. Circulating adipokines and inflammatory markers have been proposed as regulators of renal function, but their associations with eGFR in older adults and whether these relationships are independent of obesity, hypertension and diabetes remain incompletely understood.

We hypothesised that circulating adipokines and inflammatory markers are associated with kidney function (eGFR) in older adults independent of obesity, hypertension and diabetes. To investigate our hypothesis, we examined the association between eGFR and anthropometric, metabolic, and inflammatory markers, using cross-sectional data from the Oulu cohort 1945, a well-characterised cohort of individuals aged approximately 69 years. We also examined the associations separately by sex, as body composition, adiponectin levels and cardiometabolic risk differ between older men and women.

## Methods

### Study Population

The study population was based on a health survey conducted in 2001–3 among persons born in 1945 and living in the City of Oulu, in northern Finland (120 000 inhabitants, 65°01′ N, 25°28′ E) on 31 December 2001 (n = 1 332; 614 men/718 women) [13]. Of these, 996 (438 men/558 women) participated in baseline measurements in 2001–2. For the 2012–3 follow-up, 887 were invited; 168 declined to participate and five died, leaving 714 participants [14]. After excluding 14 participants with missing serum samples, 700 (294 men/406 women) had creatinine measurements. We further excluded one man with a serum creatinine of 733 µmol/L, consistent with end-stage renal disease, and 171 participants with incomplete covariate or biomarker data, including unclassifiable hypertension status. The final study population comprised 528 participants (225 men/303 women; **Figure 1**). The data collection took place over 2 years, resulting in a maximum age difference of 2 years. The study was approved by the ethical committee of the Northern Ostrobothnia Hospital District and has been carried out according to national legislation and guidelines and the Declaration of Helsinki. All participants gave written informed consent.

**Figure 1.**
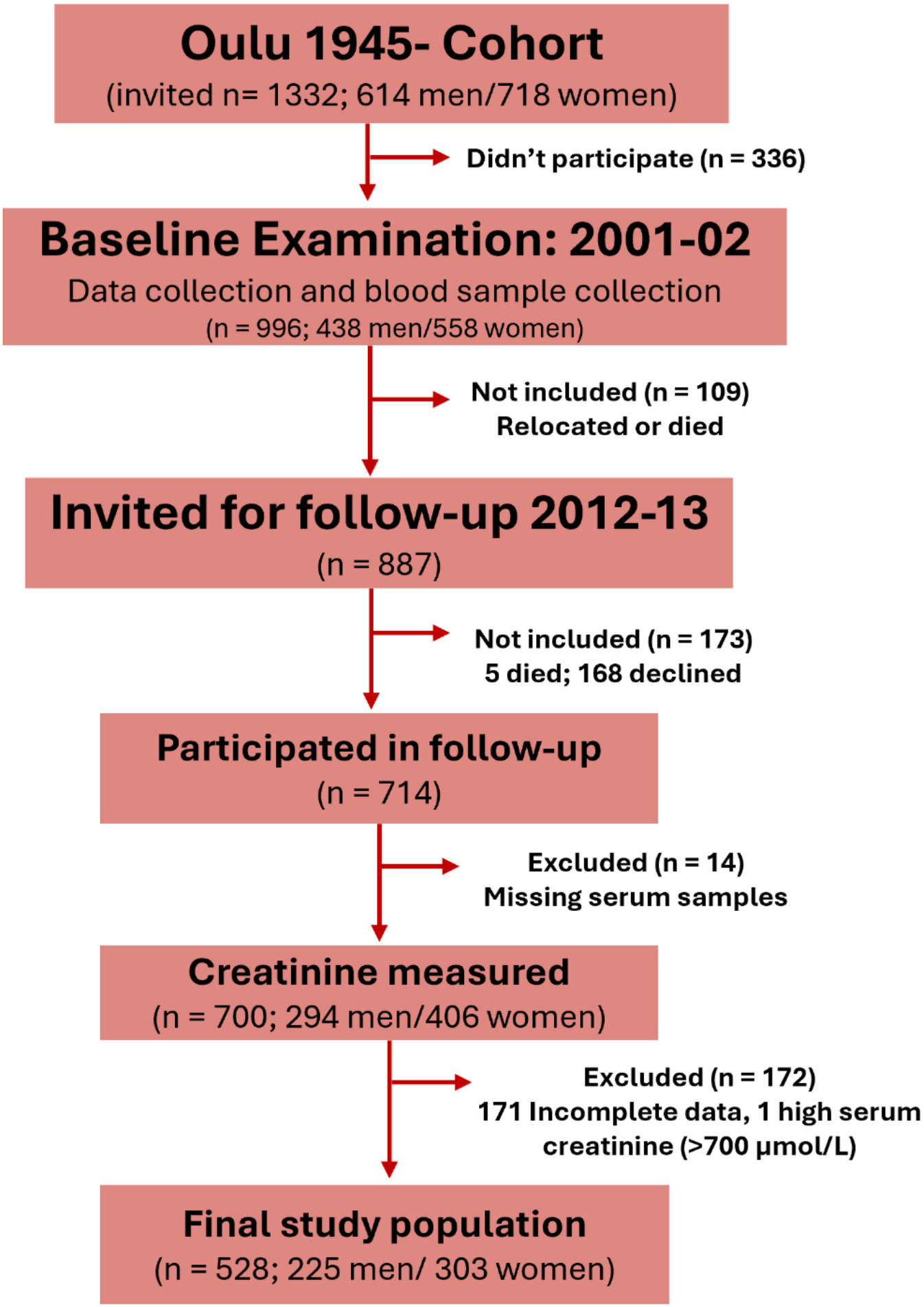
Flow chart of study participants. Alt text: Flow chart showing participant selection for the study. The diagram outlines the recruitment process from the initial cohort through eligibility assessment, exclusions, and final inclusion, ending with 528 participants (225 men and 303 women) from the Oulu Cohort 1945 who were included in the cross-sectional analysis.

### Data collection and measurements

Covariates presented in **Table 1** were collected during visits in 2012–13. Age, sex, smoking and medications were assessed by a questionnaire. Medication records were available for 479 participants and classified by Anatomical Therapeutic Chemical (ATC) code. Antihypertensive medication (ATC C02, C03, C07, C08, C09) was used to define hypertension, and other medication groups were used for description only. Hypertension was defined as measured blood pressure (BP) ≥ 140/90 mmHg or current antihypertensive medication. Type 2 diabetes (T2D) was defined based on an oral glucose tolerance test (OGTT) classification. Weight, height, waist circumference and blood pressure were measured and blood samples drawn by a licensed nurse. BMI was calculated as weight in kilograms divided by height in metres squared. Creatinine and the metabolic, adipokine and inflammatory biomarkers were analysed from the blood samples. The 14 prespecified biomarkers were the Homeostasis Model Assessment 2 indices of β-cell function, insulin sensitivity and insulin resistance (HOMA2-B, -S and -IR), the Matsuda index, resistin, leptin, adiponectin, progranulin, YKL-40, monocyte chemoattractant protein-1 (MCP-1), interleukin (IL)-1 receptor antagonist (IL-1ra), IL-6, IL-8 and high-sensitivity C-reactive protein (hs-CRP). eGFR was calculated using the race-free CKD-EPI 2021 creatinine equation, as recommended by the National Kidney Foundation and American Society of Nephrology [15].

**Table 1.** Characteristics of the study population, overall and by sex. Alt text: Baseline characteristics of the study population presented for all participants and separately for men and women. The table summarises demographic, anthropometric, clinical, biochemical, adipokine, and inflammatory marker data, including age, body mass index, kidney function measures, prevalence of long-term conditions, and circulating biomarker concentrations, with comparisons between sexes.

| **Characteristic** | **Overall<br>N = 528** | **Men<br>N = 225** | **Women<br>N = 303** | **p-value** |
|---|---|---|---|---|
| Age, years | 68.8 (0.6) | 68.8 (0.5) | 68.9 (0.6) | 0.081 |
| Hypertension (BP ≥ 140/90 mmHg or antihypertensive medication) | 440 (83.3%) | 203 (90.2%) | 237 (78.2%) | <0.001 |
| Type 2 diabetes | 76 (14.4%) | 44 (19.6%) | 32 (10.6%) | 0.005 |
| Current smoker | 68 (12.9%) | 35 (15.6%) | 33 (10.9%) | 0.147 |
| Antihypertensive medication (C02/C03/C07/C08/C09) | 246 (51.4%) | 108 (56.3%) | 138 (48.1%) | 0.097 |
| RAS blocker (C09) | 134 (28.0%) | 68 (35.4%) | 66 (23.0%) | 0.004 |
| Lipid-lowering medication (C10) | 159 (33.2%) | 72 (37.5%) | 87 (30.3%) | 0.124 |
| Antidiabetic medication (A10) | 34 (7.1%) | 15 (7.8%) | 19 (6.6%) | 0.752 |
| NSAID (M01A) | 129 (26.9%) | 37 (19.3%) | 92 (32.1%) | 0.003 |
| Systemic corticosteroid (H02AB) | 10 (2.1%) | 5 (2.6%) | 5 (1.7%) | 0.531 |
| AUDIT score | 2.0 (1.0, 4.0) | 4.0 (2.0, 7.0) | 1.0 (1.0, 3.0) | <0.001 |
| BMI, kg/m<sup>2</sup> | 27.7 (4.7) | 28.0 (4.1) | 27.5 (5.2) | 0.196 |
| Waist circumference, cm | 94.5 (13.8) | 100.5 (11.8) | 90.0 (13.5) | <0.001 |
| Systolic BP, mmHg | 144.3 (17.3) | 147.3 (16.2) | 142.1 (17.8) | <0.001 |
| Diastolic BP, mmHg | 85.8 (9.7) | 86.8 (9.5) | 85.0 (9.7) | 0.030 |
| Creatinine, µmol/L | 69.7 (15.3) | 77.8 (15.8) | 63.6 (11.7) | <0.001 |
| eGFR, mL/min/1.73 m<sup>2</sup> | 88.8 (11.6) | 90.1 (11.5) | 87.8 (11.5) | 0.021 |
| eGFR category |  |  |  | 0.081 |
| <60 | 10 (1.9%) | 4 (1.8%) | 6 (2.0%) |  |
| 60-89 | 202 (38.3%) | 74 (32.9%) | 128 (42.2%) |  |
| ≥90 | 316 (59.8%) | 147 (65.3%) | 169 (55.8%) |  |
| HOMA2-B | 102.7 (82.5, 127.8) | 98.5 (78.7, 125.3) | 105.2 (84.6, 130.3) | 0.066 |
| HOMA2-S | 61.7 (43.4, 87.6) | 59.2 (39.8, 84.8) | 63.2 (45.5, 88.5) | 0.200 |
| HOMA2-IR | 1.6 (1.1, 2.3) | 1.7 (1.2, 2.5) | 1.6 (1.1, 2.2) | 0.197 |
| Matsuda index | 57.7 (37.0, 88.1) | 54.9 (33.7, 86.9) | 62.5 (39.0, 89.2) | 0.080 |
| Resistin, ng/mL | 14.8 (12.3, 18.3) | 15.1 (12.6, 19.0) | 14.5 (12.1, 17.7) | 0.056 |
| Leptin, ng/mL | 15.2 (8.0, 29.4) | 8.7 (4.6, 14.1) | 24.1 (14.1, 38.4) | <0.001 |
| Adiponectin, µg/mL | 6.1 (4.3, 8.2) | 4.4 (3.4, 6.2) | 7.1 (5.6, 9.3) | <0.001 |
| Progranulin, ng/mL | 50.3 (44.3, 57.0) | 48.3 (42.1, 55.4) | 51.7 (46.4, 57.6) | <0.001 |
| YKL-40, ng/mL | 63.9 (46.4, 96.1) | 68.0 (48.2, 113.6) | 59.7 (44.9, 87.5) | 0.002 |
| MCP-1, pg/mL | 215.7 (160.0, 296.2) | 220.9 (163.0, 319.0) | 209.7 (158.4, 280.0) | 0.153 |
| IL-8, pg/mL | 12.7 (10.2, 16.4) | 12.3 (10.1, 16.1) | 13.1 (10.4, 16.6) | 0.265 |
| IL-1ra, pg/mL | 370.9 (287.2, 481.8) | 369.0 (283.0, 486.3) | 375.0 (288.0, 479.8) | 0.523 |
| IL-6, pg/mL | 1.2 (0.9, 2.1) | 1.4 (0.9, 2.6) | 1.1 (0.8, 1.8) | 0.003 |
| hs-CRP, mg/L | 1.3 (0.7, 2.9) | 1.3 (0.6, 2.7) | 1.4 (0.7, 3.1) | 0.364 |

*Note.* BMI, body mass index; BP, blood pressure; eGFR, estimated glomerular filtration rate (CKD-EPI 2021 creatinine equation); RAS, renin-angiotensin system; NSAID, non-steroidal anti-inflammatory drug; AUDIT, Alcohol Use Disorders Identification Test; IQR, interquartile range; SD, standard deviation. Values are mean (SD), median (IQR) or n (%). Medication data were available for 479 participants and waist circumference for 527; age was set to the cohort for 47 participants. *P*-values (men vs women) are from t-tests, Kruskal–Wallis tests, χ<sup>2</sup> tests or Fisher’s exact tests, as appropriate, and are not corrected for multiple testing.

### Statistical Analyses

Baseline characteristics were summarised for the overall cohort and stratified by sex. Continuous variables are presented as mean ± standard deviation (SD) or, for skewed variables, median (interquartile range), and categorical variables as counts and percentages. Sex differences in characteristics were tested with t-tests, Kruskal-Wallis tests, χ^2^ tests or Fisher’s exact tests, as appropriate.

Associations between eGFR and anthropometric, metabolic, and inflammatory markers were described using unadjusted Spearman rank correlation coefficients (ρ), given the non-normal distribution of several biomarkers.

Independently of the correlation results, all 14 prespecified biomarkers were analysed with multivariable linear regression, with eGFR as the dependent variable, in the pooled sample and separately in men and women. A separate model was fitted for each biomarker. Biomarkers were log-transformed to reduce skewness and standardised to the SD of the full sample, so that estimates in men and women are on the same scale. Models were adjusted for hypertension, T2D, BMI, current smoking and alcohol consumption (Alcohol Use Disorders Identification Test [AUDIT] score), and additionally for sex in the pooled model. Covariates were selected a priori based on biological plausibility and known associations with kidney function and cardiometabolic risk. Results are presented as β (change in eGFR per 1 SD of the log-transformed biomarker) with 95% confidence intervals (CIs). *p*-values were corrected for multiple testing across the 14 biomarkers within each regression analysis (pooled, men, women), and across the 18 variables in the correlation analysis, using the Benjamini–Hochberg false discovery rate procedure, with adjusted p-values (q) < 0.05 considered significant. As a sensitivity analysis, partial Spearman correlations conditional on the same covariates were calculated **(Appendix 4)**. Effect modification by sex was tested with a marker × sex interaction term to the pooled model **(Appendix 5)**. Finally, the pooled models were repeated after restricting the sample to participants with BMI < 30 kg/m^2^ and BMI < 35 kg/m^2^ **(Appendix 3)**.

Analyses were restricted to participants with complete data on eGFR, all covariates and all 14 biomarkers (complete-case analysis, n = 528). Age, which enters the eGFR equation, was missing for 47 participants and was set to the cohort mean (68.9 years). As all participants were born in 1945, this changes eGFR by less than 1%. For descriptive comparisons, a two-sided *p*-value < 0.05 was considered statistically significant. All analyses were conducted using R version 4.6.1. Claude (Anthropic) provided R coding assistance, and scripts and results were verified by the authors.

## Results

### Study Population

We examined 528 participants from the Oulu cohort 1945. Mean age was 68.8 ± 0.5 years in men and 68.9 ± 0.6 years in women (*p* = 0.081), indicating a well age-matched population. Characteristics by sex are shown in **Table 1**. Men had a higher prevalence of hypertension (90.2% vs 78.2%, *p* < 0.001), higher systolic BP (147.3 ± 16.2 mmHg vs 142.1 ± 17.8 mmHg, *p* < 0.001), diastolic BP (86.8 ± 9.5 mmHg vs 85.0 ± 9.7 mmHg, *p* = 0.030), a higher prevalence of T2D (19.6% vs 10.6%, *p* = 0.005) and larger waist circumference (100.5 ± 11.8 cm vs 90.0 ± 13.5 cm, *p* < 0.001) than women, whereas BMI did not differ significantly between sexes (28.0 ± 4.1 vs 27.5 ± 5.2, *p* = 0.196). Smoking did not differ between men and women (15.6% vs 10.9%, *p* = 0.147), but AUDIT scores were higher in men (median 4.0, IQR 2.0–7.0) than in women (1.0, 1.0–3.0, *p* < 0.001). Regarding renal function, men had higher serum creatinine level (77.8 ± 15.8 vs 63.6 ± 11.7 µmol/L, *p* < 0.001) and eGFR (90.1 ± 11.5 vs 87.8 ± 11.5 mL/min/1.73 m^2^, *p* = 0.021) than women.

Among the 479 participants with medication data, men used renin–angiotensin system (RAS) blockers (C09) more often than women (35.4% vs 23.0%; *p* = 0.004), while women used more non-steroidal anti-inflammatory drugs (NSAIDs, M01A) than men (32.1% vs 19.3%; *p* = 0.003). With respect to metabolic and inflammatory markers, men had significantly higher levels of IL-6 (median 1.4 IQR 0.9–2.6 pg/mL vs 1.1 IQR 0.8– 1.8 pg/mL; *p* = 0.003) and YKL-40 (median 68.0 IQR 48.2–113.6 ng/mL vs 59.7 IQR 44.9–87.5 ng/mL; *p* = 0.002).

Significant sex differences were observed in adipokines: women had markedly higher levels of leptin (median 24.1 IQR 14.1–38.4 ng/mL vs 8.7 IQR 4.6–14.1 ng/mL; *p* < 0.001), adiponectin (median 7.1 IQR 5.6–9.3 µg/mL vs 4.4 IQR 3.4–6.2 µg/mL; *p* < 0.001) and progranulin (median 51.7 IQR 46.4–57.6 ng/mL vs 48.3 IQR 42.1–55.4 ng/mL; *p* < 0.001) than in men.

### Correlations between eGFR and metabolic and inflammatory biomarkers

Unadjusted Spearman correlations between eGFR and anthropometric, clinical, metabolic, and inflammatory variables are shown in Figure 2 and Appendix 1. eGFR was inversely correlated with resistin (ρ = −0.244, q < 0.001), leptin (ρ = −0.123, q = 0.028), IL-1ra (ρ = −0.125, q = 0.028), and HOMA2-B (ρ = −0.114, q = 0.039). BMI, waist circumference and blood pressure were not correlated with eGFR (all q > 0.1).

**Figure 2.**
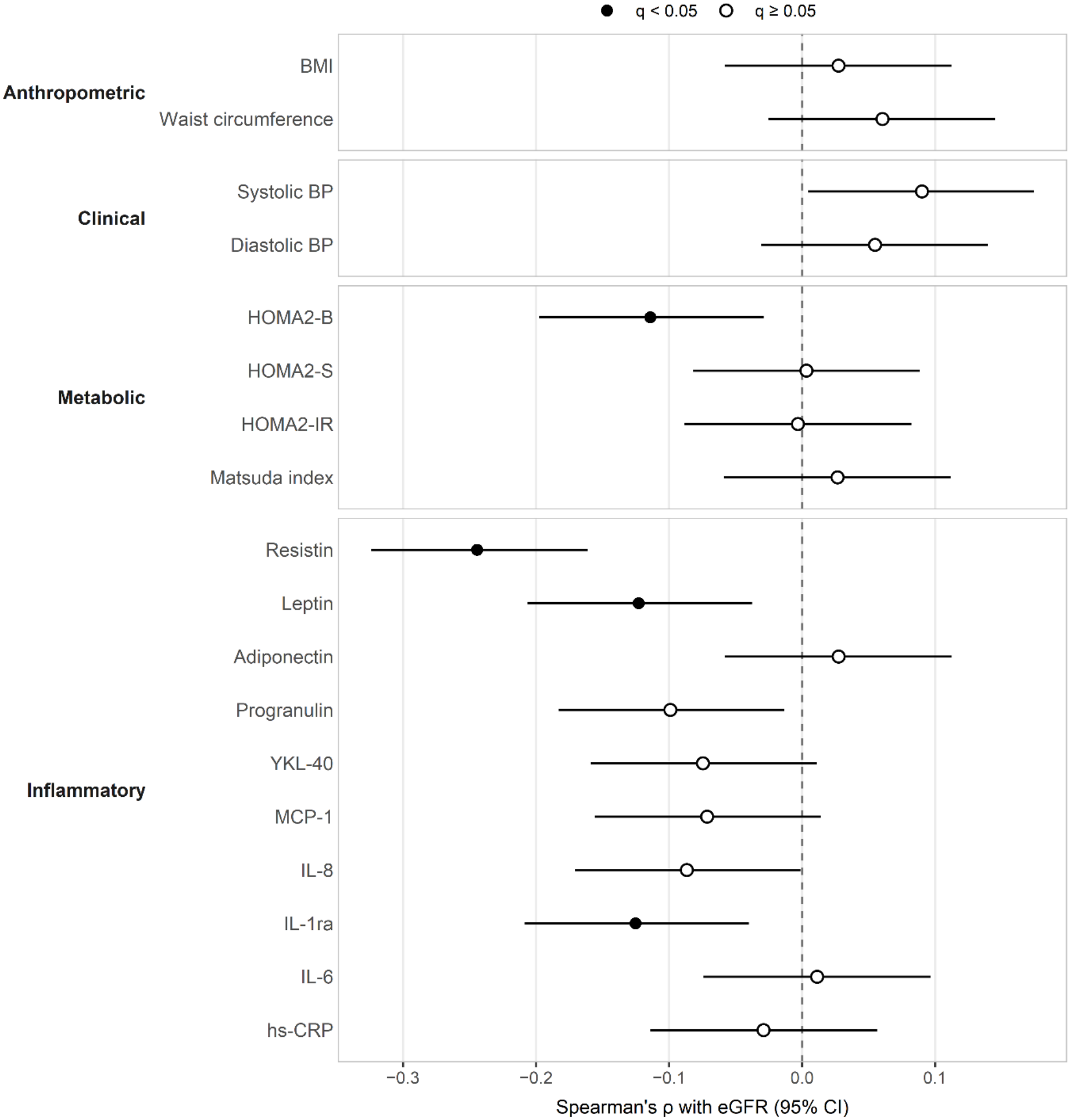
Unadjusted Spearman associations with eGFR. Points show Spearman’s rank correlation coefficient (ρ) between each variable and eGFR in all participants (n = 528; waist circumference n = 527), with 95% confidence intervals. Variables are on their original scale, grouped by domain and in the same order as Figure 3. Filled points indicate Benjamini–Hochberg q < 0.05 across the 18 variables shown. BMI and waist circumference appear only here because they are covariates in the regression models (Figure 3). eGFR, estimated glomerular filtration rate (CKD-EPI 2021 creatinine equation); BMI, body mass index; BP, blood pressure.

### Multivariable associations between eGFR and metabolic and inflammatory markers

Results are expressed as β, the change in eGFR (mL/min/1.73m^2^) per 1 SD of log-biomarker (95% CI). **Figure 3** shows the fully adjusted associations of the 14 log-transformed biomarkers with eGFR, overall and by sex.

**Figure 3.**
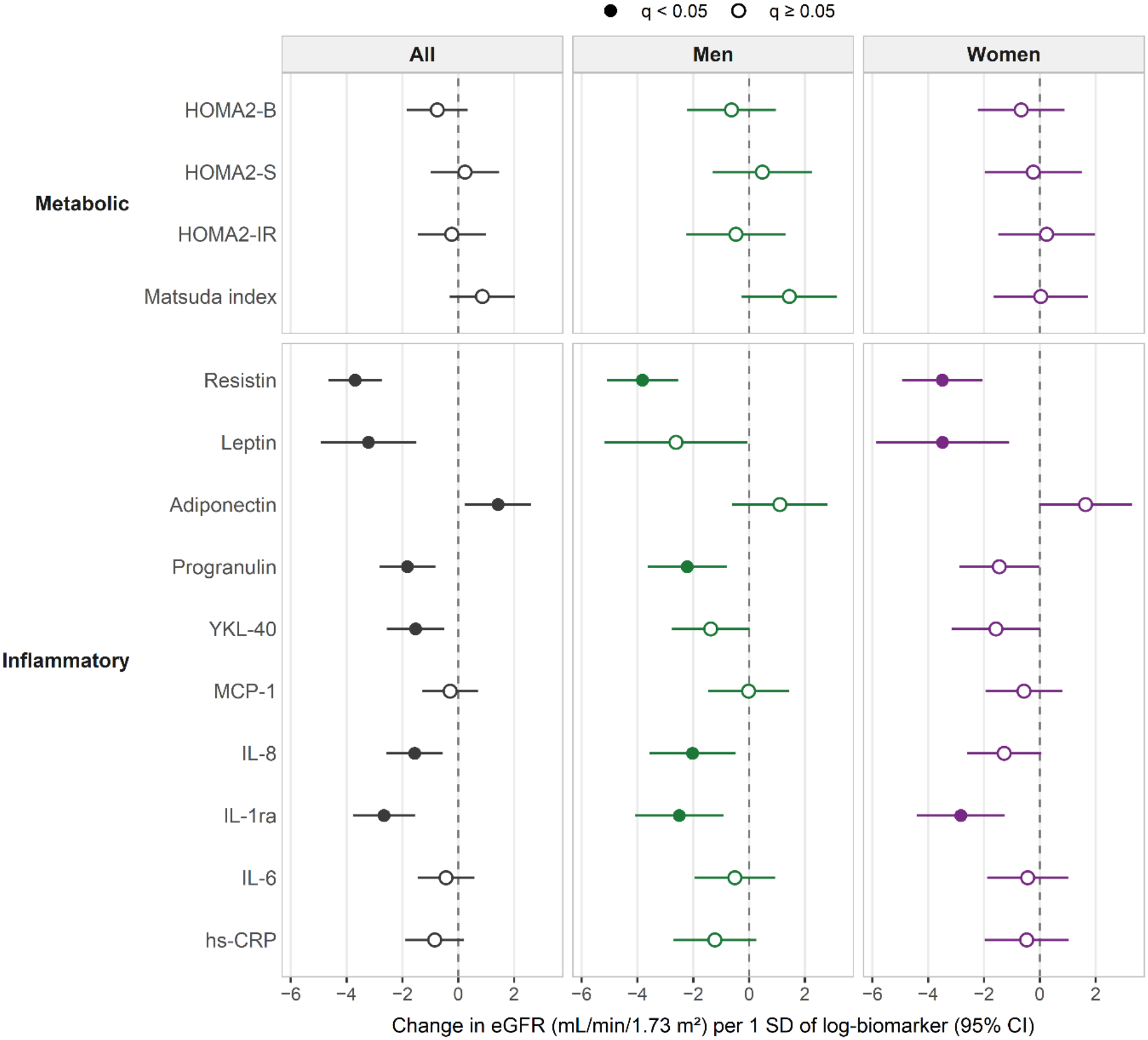
Fully adjusted associations of log-transformed biomarkers with eGFR. Estimates are β coefficients (change in eGFR, mL/min/1.73 m^2^, per 1 SD of the log-transformed biomarker) with 95% CI, from separate multivariable linear regression models for each biomarker in all participants (n = 528), men (n = 225) and women (n = 303). The SD is the pooled full-sample SD, so the three panels share a common scale. Models are adjusted for BMI, hypertension, type 2 diabetes, current smoking and AUDIT score, and additionally for sex in the pooled panel (All). Filled points indicate Benjamini–Hochberg q < 0.05 across the 14 biomarkers within each panel. eGFR, estimated glomerular filtration rate (CKD-EPI 2021 creatinine equation); BMI, body mass index; AUDIT, Alcohol Use Disorders Identification Test; CI, confidence interval; SD, standard deviation.

Among the metabolic markers, neither the HOMA2 indices nor the Matsuda index was significantly associated with eGFR in the pooled analysis or in either sex-stratified model (all q > 0.1).

Among the adipokine and inflammatory markers, several associations reached significance in the pooled analysis. Resistin (β = −3.70, q < 0.001), leptin (β = −3.22, q = 0.001), progranulin (β = −1.82, q = 0.001), YKL-40 (β = −1.53, q = 0.009), IL-8 (β = −1.56, q = 0.007) and IL-1ra (β = −2.66, q < 0.001) were inversely associated with eGFR, whereas only adiponectin (β = 1.43, q = 0.037) was positively associated with eGFR **(Figure 3; Appendix 2)**. Partial Spearman correlations were broadly, except that progranulin did not reach q < 0.05 (q = 0.054) and HOMA2-B did (ρ = −0.108, q = 0.037) **(Appendix 4)**.

In sex-stratified models, resistin and IL-1ra were inversely associated with eGFR in both women (β = −3.49; q < 0.001 and β = −2.83, q = 0.003 respectively) and men (β = −3.82; q < 0.001 and β = −2.50; q = 0.011 respectively). In addition, leptin was inversely associated with eGFR in women (β = −3.49, q = 0.020), and progranulin (β = −2.21; q = 0.011) and IL-8 (β = −2.02, q = 0.037) in men. YKL-40 and adiponectin did not reach significance in either sex, although both were significant in the pooled analysis. However, no marker × sex interaction reached *p* < 0.05 **(Appendix 5)**, so differences between the sex-specific estimates are more consistent with differences in precision than with effect modification.

To examine whether these associations depended on participants with obesity, we repeated the pooled analyses restricted to participants with BMI < 30 kg/m^2^ (n = 394) and BMI < 35 kg/m^2^ (n = 488). All seven associations remained at q < 0.05 with BMI < 35 kg/m^2^. With BMI < 30 kg/m^2^, resistin, leptin, IL-1ra and progranulin remained significant, whereas adiponectin, YKL-40 and IL-8 no longer reached q < 0.05 (q = 0.221, 0.053 and 0.053 respectively), with modest changes in their estimates (β = 1.43 to 1.14, −1.53 to −1.37 and −1.56 to −1.33 respectively), consistent with the smaller sample size **(Appendix 3)**.

## Discussion

In our cross-sectional study of 528 adults aged around 69 years, men had a higher prevalence of T2D and hypertension, as well as higher levels of eGFR, creatinine, systolic BP, diastolic BP, waist circumference, IL-6 and YKL-40. Leptin, adiponectin, and progranulin serum levels were higher in women. Men used RAS blockers more often, possibly reflecting higher prevalence of cardiovascular disease among men, a setting in which RAS blockers are frequently recommended [16], whereas women used NSAIDs more often [17].

These sex-specific differences likely reflect known variations in body composition, fat distribution, hormonal regulation, immune ageing and tissue dynamics. The higher prevalence of T2D in older men has been linked to greater visceral adipose tissue [18], which has stronger metabolic and inflammatory effects than subcutaneous adipose tissue and can impact renal function. BMI may inaccurately reflect body fat distribution, which is a key factor in the risk of renal function impairment [19]. Furthermore, in older adults, BMI may provide an incomplete assessment of body composition, as age-related loss of muscle mass (sarcopenia) can coexist with increased adiposity [11]. Higher serum creatinine levels in men are expected, as serum creatinine is a byproduct of muscle metabolism and men generally possess a higher muscle mass than women even with sarcopenia [20]. Higher levels of IL-6 and YKL-40 are also frequently reported in older men consistent with our findings. YKL-40 is secreted by several cell types, including macrophages and neutrophils, and IL-6 stimulates its production [21]. Plasma IL-6 increases with age in both healthy men and women, and older men have higher circulating IL-6 levels than women of similar age despite greater muscle strength [22]. Inflammatory and adipokine biomarkers may therefore provide more biologically relevant information than anthropometric measures when evaluating renal function in ageing populations.

Among all biomarkers, resistin demonstrated the strongest inverse association with eGFR levels in both correlation and multiple linear regression analyses. This finding is consistent with previous studies reporting an inverse relationship between serum resistin levels and kidney function [23–25]. Resistin is predominantly produced by inflammatory cells (mostly macrophages), and activation of the inflammatory cascade enhances resistin expression [26]. Marouga et al. suggested that resistin contributes to endothelial dysfunction and pro-inflammatory signalling, although it remains uncertain whether elevated circulating resistin directly contributes to CKD progression or primarily reflects increased systemic inflammation and reduced renal clearance [24]. Importantly, this association persisted after full adjustment and after excluding participants with obesity, suggesting independence from traditional cardiometabolic risk factors.

Women have higher leptin concentrations than men at all levels of BMI, due to a larger adipose tissue mass and a higher leptin production per unit of adipose tissue [27]. Our inverse association between leptin and eGFR aligns with a previous longitudinal study demonstrating that elevated leptin was associated with declining GFR over time in older adults [27]. Kidneys play a major role in leptin clearance, and elevated circulating leptin levels may represent impaired renal function [28]. Leptin also promotes inflammation by increasing pro-inflammatory cytokines including IL-1, tumour necrosis factor-α (TNF-α) and IL-6, potentially contributing to renal inflammation and injury [29]. Consistent with previous studies, IL-1ra and leptin were strongly associated with kidney function parameters [30]. Elevated levels may reflect both impaired renal clearance and renal inflammation, while other studies have reported stronger associations with IL-6 and MCP-1 [31].

Progranulin was identified as an adipokine in cellular models of insulin resistance [32]. Although evidence linking progranulin to eGFR remains limited, previous studies have demonstrated increasing circulating levels of progranulin with CKD independent of age, sex and BMI although the underlying mechanism remains unclear [33]. In our study, resistin, leptin, progranulin and IL-1ra were consistently inversely associated with eGFR after adjustment and after excluding participants with obesity. The associations with IL-8, YKL-40 and adiponectin were present in the full sample and at BMI < 35 kg/m^2^, but not at BMI < 30 kg/m^2^. IL-6, hs-CRP and MCP-1 showed no significant association in any analysis. This suggests that distinct inflammatory pathways relate differently to kidney function, consistent with chronic low-grade inflammation (inflammaging) independent of major metabolic disorders.

Our study has strengths and limitations. Its strengths include the population-based design, the narrow age range, which minimises confounding by age, a prespecified panel of biomarkers analysed in a single complete-case sample, sensitivity analyses excluding participants with obesity, and control of the false discovery rate. Because of the cross-sectional design, our findings do not allow conclusions regarding causality or direction. Furthermore, several of the markers studied are cleared by the kidney, so reduced filtration may itself raise their circulating levels. Renal function was estimated from a single creatinine measurement; in older adults, cystatin C-based eGFR better predicts all-cause mortality, because creatinine-based estimates may overestimate GFR in those with low muscle mass [34]. Finally, as all participants were born in 1945 and lived in one Finnish city, generalisability to other populations may be limited.

In conclusion, our data suggest that higher circulating resistin, leptin, IL-1ra and progranulin were associated with lower eGFR in older adults, independent of BMI, hypertension, T2D, smoking, alcohol use and sex. Resistin showed the strongest association with lower eGFR. These findings suggest that adipokine and inflammatory markers may provide additional insight into renal ageing beyond traditional metabolic markers and obesity. Further investigation is needed to clarify the biological mechanisms linking inflammation and kidney ageing and to evaluate whether these biomarkers can aid in the early identification of individuals at increased risk of progressive renal dysfunction.

## Data Availability

The data that support the findings of this study are not publicly available due to legal and ethical restrictions protecting participant privacy. Oulu1945 cohort data are administered by the Infrastructure for Population Studies, Faculty of Medicine, University of Oulu, and are available to qualified researchers for academic research purposes upon approval of a research plan and material request via the Northern Finland Birth Cohorts (NFBC) portal (https://www.oulu.fi/en/university/faculties-and-units/faculty-medicine/northern-finland-birth-cohorts-and-arctic-biobank).

## Supplementary data (appendices)

Appendix 1. Unadjusted Spearman correlation of anthropometric, clinical, metabolic and inflammatory variables with eGFR.

Appendix 2. Fully adjusted associations of log-transformed biomarkers with eGFR, overall and by sex

Appendix 3. Fully adjusted associations of log-transformed biomarkers with eGFR in all participants and after excluding participants with BMI ≥ 30 kg/m^2^ and BMI ≥ 35 kg/m^2^.

Appendix 4. Partial Spearman correlation of metabolic and inflammatory variables with eGFR, overall and by sex.

Appendix 5. Marker × sex interaction in the association of metabolic and inflammatory variables with eGFR.

