## Supplementary Material for "Association of Metabolic and Inflammatory Biomarkers with Kidney Function in Older Adults: A Cross-Sectional Population-Based Study"

### Contents


Appendix 1. Unadjusted Spearman correlation of anthropometric, clinical, metabolic and inflammatory variables with eGFR.

Appendix 2. Fully adjusted associations of log-transformed biomarkers with eGFR, overall and by sex

Appendix 3. Fully adjusted associations of log-transformed biomarkers with eGFR in all participants and after excluding participants with BMI $\geq 30$ kg/m$^2$ and BMI $\geq 35$ kg/m$^2$.

Appendix 4. Partial Spearman correlation of metabolic and inflammatory variables with eGFR, overall and by sex.

Appendix 5. Marker $\times$ sex interaction in the association of metabolic and inflammatory variables with eGFR.

### *Appendix 1. Unadjusted Spearman correlation of anthropometric, clinical, metabolic and inflammatory variables with eGFR.*

| Domain | Marker | $\rho$ (95% CI) | q |
|---|---|---|---|
| Anthropometric | BMI | 0.027 (−0.058 to 0.112) | 0.649 |
| | Waist circumference | 0.060 (−0.025 to 0.145) | 0.299 |
| Clinical | Systolic BP | 0.090 (0.005 to 0.174) | 0.115 |
| | Diastolic BP | 0.055 (−0.031 to 0.140) | 0.341 |
| Metabolic | HOMA2-B | −0.114 (−0.198 to −0.029) | 0.039 |
| | HOMA2-S | 0.003 (−0.082 to 0.089) | 0.943 |
| | HOMA2-IR | −0.003 (−0.088 to 0.082) | 0.943 |
| | Matsuda index | 0.027 (−0.059 to 0.112) | 0.649 |
| Inflammatory | Resistin | −0.244 (−0.324 to −0.161) | <0.001 |
| | Leptin | −0.123 (−0.206 to −0.038) | 0.028 |
| | Adiponectin | 0.027 (−0.058 to 0.113) | 0.649 |
| | Progranulin | −0.099 (−0.183 to −0.014) | 0.082 |
| | YKL-40 | −0.075 (−0.159 to 0.011) | 0.196 |
| | MCP-1 | −0.071 (−0.156 to 0.014) | 0.202 |
| | IL-8 | −0.087 (−0.171 to −0.001) | 0.120 |
| | IL-1ra | −0.125 (−0.209 to −0.040) | 0.028 |
| | IL-6 | 0.011 (−0.074 to 0.097) | 0.895 |
| | hs-CRP | −0.029 (−0.114 to 0.057) | 0.649 |

*Note.* eGFR, estimated glomerular filtration rate (CKD-EPI 2021 creatinine equation, race-free); BMI, body mass index; BP, blood pressure; CI, confidence interval. $\rho$, Spearman's rank correlation coefficient between the variable and eGFR, with its 95% CI. q, Benjamini–Hochberg false discovery rate across the 18 variables. $n = 528$ for every variable except waist circumference ($n = 527$). These are the estimates plotted in Figure 2.

### ***Appendix 2: Fully adjusted associations of log-transformed biomarkers with eGFR, overall and by sex.***

| | | **All (n = 528)** | | **Men (n = 225)** | | **Women (n = 303)** | |
| --- | --- | --- | --- | --- | --- | --- | --- |
| **Domain** | **Marker** | **β (95% CI)** | **q** | **β (95% CI)** | **q** | **β (95% CI)** | **q** |
| Metabolic | HOMA2-B | −0.75 (−1.84 to 0.34) | 0.246 | −0.63 (−2.22 to 0.96) | 0.612 | −0.67 (−2.22 to 0.89) | 0.649 |
| | HOMA2-S | 0.24 (−0.98 to 1.46) | 0.707 | 0.48 (−1.30 to 2.25) | 0.648 | −0.24 (−1.97 to 1.50) | 0.851 |
| | HOMA2-IR | −0.23 (−1.46 to 0.99) | 0.707 | −0.47 (−2.25 to 1.30) | 0.648 | 0.24 (−1.49 to 1.98) | 0.851 |
| | Matsuda index | 0.86 (−0.31 to 2.03) | 0.230 | 1.44 (−0.27 to 3.15) | 0.185 | 0.03 (−1.65 to 1.72) | 0.969 |
| Inflammatory | Resistin | −3.70 (−4.65 to −2.74) | <0.001 | −3.82 (−5.10 to −2.54) | <0.001 | −3.49 (−4.94 to −2.05) | <0.001 |
| | Leptin | −3.22 (−4.93 to −1.50) | 0.001 | −2.62 (−5.17 to −0.06) | 0.124 | −3.49 (−5.87 to −1.10) | 0.020 |
| | Adiponectin | 1.43 (0.24 to 2.61) | 0.037 | 1.10 (−0.61 to 2.81) | 0.319 | 1.64 (−0.03 to 3.30) | 0.121 |
| | Progranulin | −1.82 (−2.82 to −0.82) | 0.001 | −2.21 (−3.63 to −0.80) | 0.011 | −1.45 (−2.88 to −0.02) | 0.121 |
| | YKL-40 | −1.53 (−2.56 to −0.49) | 0.009 | −1.37 (−2.77 to 0.02) | 0.124 | −1.57 (−3.16 to 0.02) | 0.121 |
| | MCP-1 | −0.29 (−1.29 to 0.71) | 0.660 | −0.02 (−1.47 to 1.44) | 0.981 | −0.57 (−1.95 to 0.81) | 0.649 |
| | IL-8 | −1.56 (−2.57 to −0.55) | 0.007 | −2.02 (−3.57 to −0.48) | 0.037 | −1.28 (−2.61 to 0.06) | 0.121 |
| | IL-1ra | −2.66 (−3.77 to −1.55) | <0.001 | −2.50 (−4.08 to −0.92) | 0.011 | −2.83 (−4.41 to −1.26) | 0.003 |
| | IL-6 | −0.44 (−1.46 to 0.58) | 0.506 | −0.51 (−1.95 to 0.93) | 0.621 | −0.44 (−1.89 to 1.02) | 0.707 |
| | hs-CRP | −0.84 (−1.89 to 0.21) | 0.203 | −1.22 (−2.71 to 0.26) | 0.185 | −0.47 (−1.98 to 1.03) | 0.707 |

*Note.* eGFR, estimated glomerular filtration rate (CKD-EPI 2021 creatinine equation, race-free); BMI, body mass index; AUDIT, Alcohol Use Disorders Identification Test; CI, confidence interval; SD, standard deviation; HOMA2-IR, HOMA2 insulin resistance; HOMA2-S, HOMA2 insulin sensitivity. Values are β coefficients with 95% CI from multivariable linear regression of eGFR on the natural-log-transformed biomarker, standardised to one pooled-sample SD of the log-marker, so β is the change in eGFR (mL/min/1.73 $m^2$) per 1 SD higher log-marker and is comparable across markers and across columns. Models are adjusted for BMI, hypertension (measured blood pressure ≥ 140/90 mmHg or current antihypertensive medication, ATC C02/C03/C07/C08/C09), type 2 diabetes, current smoking and AUDIT score, and additionally for sex in the pooled (All) columns. q, Benjamini–Hochberg false discovery rate across the 14 biomarkers within each stratum; the pooled column is the primary analysis. The number of participants is given in each column-group header. Confidence intervals are wider in the smaller stratum. The test of a sex difference is shown in Appendix 5. HOMA2-IR and HOMA2-S are reciprocals of one another.

#### ***Appendix 3: Fully adjusted associations of log-transformed biomarkers with eGFR in all participants and after excluding participants with BMI ≥ 30 $kg/m^2$ and BMI ≥ 35 $kg/m^2$.***

| | | Primary (n = 528) | | BMI < 30 $kg/m^2$ (n = 394) | | BMI < 35 $kg/m^2$ (n = 488) | |
|---|---|---|---|---|---|---|---|
| **Domain** | **Marker** | **β (95% CI)** | **q** | **β (95% CI)** | **q** | **β (95% CI)** | **q** |
| Metabolic | HOMA2-B | −0.75 (−1.84 to 0.34) | 0.246 | −0.77 (−2.04 to 0.50) | 0.406 | −0.95 (−2.09 to 0.19) | 0.158 |
| | HOMA2-S | 0.24 (−0.98 to 1.46) | 0.707 | −0.01 (−1.43 to 1.42) | 0.994 | 0.41 (−0.87 to 1.69) | 0.631 |
| | HOMA2-IR | −0.23 (−1.46 to 0.99) | 0.707 | 0.02 (−1.41 to 1.45) | 0.994 | −0.40 (−1.68 to 0.88) | 0.631 |
| | Matsuda index | 0.86 (−0.31 to 2.03) | 0.230 | 0.32 (−1.13 to 1.76) | 0.848 | 1.04 (−0.21 to 2.28) | 0.158 |
| Inflammatory | Resistin | −3.70 (−4.65 to −2.74) | <0.001 | −3.55 (−4.64 to −2.46) | <0.001 | −3.67 (−4.66 to −2.67) | <0.001 |
| | Leptin | −3.22 (−4.93 to −1.50) | 0.001 | −2.87 (−4.84 to −0.90) | 0.015 | −3.38 (−5.20 to −1.57) | 0.001 |
| | Adiponectin | 1.43 (0.24 to 2.61) | 0.037 | 1.14 (−0.26 to 2.54) | 0.221 | 1.46 (0.21 to 2.71) | 0.044 |
| | Progranulin | −1.82 (−2.82 to −0.82) | 0.001 | −1.91 (−3.03 to −0.79) | 0.004 | −1.80 (−2.83 to −0.76) | 0.003 |
| | YKL-40 | −1.53 (−2.56 to −0.49) | 0.009 | −1.37 (−2.54 to −0.21) | 0.053 | −1.63 (−2.71 to −0.54) | 0.009 |
| | MCP-1 | −0.29 (−1.29 to 0.71) | 0.660 | −0.13 (−1.24 to 0.97) | 0.953 | −0.21 (−1.23 to 0.82) | 0.690 |
| | IL-8 | −1.56 (−2.57 to −0.55) | 0.007 | −1.33 (−2.48 to −0.19) | 0.053 | −1.30 (−2.35 to −0.25) | 0.035 |
| | IL-1ra | −2.66 (−3.77 to −1.55) | <0.001 | −2.87 (−4.14 to −1.59) | <0.001 | −2.74 (−3.90 to −1.57) | <0.001 |
| | IL-6 | −0.44 (−1.46 to 0.58) | 0.506 | −0.27 (−1.44 to 0.90) | 0.848 | −0.26 (−1.31 to 0.78) | 0.671 |
| | hs-CRP | −0.84 (−1.89 to 0.21) | 0.203 | −0.29 (−1.49 to 0.90) | 0.848 | −0.55 (−1.65 to 0.55) | 0.461 |

*Note.* eGFR, estimated glomerular filtration rate (CKD-EPI 2021 creatinine equation, race-free); BMI, body mass index; AUDIT, Alcohol Use Disorders Identification Test; CI, confidence interval; SD, standard deviation. Values are β coefficients with 95% CI from linear regression of eGFR on the natural-log-transformed biomarker, standardised to one SD of the log-marker in the full analysis sample, so β is the change in eGFR (mL/min/1.73 $m^2$) per 1 SD higher log-marker and is comparable across all three columns. All models are fitted in the pooled sample and adjusted for BMI, hypertension (measured blood pressure ≥ 140/90 mmHg or current antihypertensive medication, ATC C02/C03/C07/C08/C09), type 2 diabetes, sex, current smoking and AUDIT score. Primary is the full complete-case sample; the two BMI columns are nested subsets of it, restricted to the stated threshold in $kg/m^2$. q, Benjamini–Hochberg false discovery rate across the 14 biomarkers within each sample. The number of participants is given in each column-group header. Restricting the sample reduces n, so a change in q between columns reflects both the change in the estimate and the change in precision. HOMA2-IR and HOMA2-S are reciprocals of one another.

### *Appendix 4: Partial Spearman correlation of metabolic and inflammatory variables with eGFR, overall and by sex.*

| | | All (n = 528) | | Men (n = 225) | | Women (n = 303) | |
|---|---|---|---|---|---|---|---|
| **Domain** | **Marker** | **$\rho$ (partial)** | **q** | **$\rho$ (partial)** | **q** | **$\rho$ (partial)** | **q** |
| Metabolic | HOMA2-B | −0.108 | 0.037 | −0.070 | 0.494 | −0.120 | 0.091 |
| | HOMA2-S | 0.035 | 0.461 | 0.053 | 0.494 | 0.003 | 0.974 |
| | HOMA2-IR | −0.035 | 0.461 | −0.053 | 0.494 | −0.004 | 0.974 |
| | Matsuda index | 0.057 | 0.275 | 0.113 | 0.265 | 0.002 | 0.974 |
| Inflammatory | Resistin | −0.268 | <0.001 | −0.295 | <0.001 | −0.239 | <0.001 |
| | Leptin | −0.143 | 0.005 | −0.093 | 0.399 | −0.164 | 0.022 |
| | Adiponectin | 0.116 | 0.029 | 0.143 | 0.181 | 0.098 | 0.159 |
| | Progranulin | −0.095 | 0.054 | −0.139 | 0.181 | −0.059 | 0.477 |
| | YKL-40 | −0.105 | 0.038 | −0.050 | 0.494 | −0.142 | 0.050 |
| | MCP-1 | −0.077 | 0.122 | −0.057 | 0.494 | −0.098 | 0.159 |
| | IL-8 | −0.100 | 0.044 | −0.073 | 0.494 | −0.120 | 0.091 |
| | IL-1ra | −0.167 | <0.001 | −0.129 | 0.194 | −0.185 | 0.009 |
| | IL-6 | −0.020 | 0.654 | −0.044 | 0.513 | 0.006 | 0.974 |
| | hs-CRP | −0.040 | 0.458 | −0.050 | 0.494 | −0.028 | 0.877 |

*Note.* eGFR, estimated glomerular filtration rate (CKD-EPI 2021 creatinine equation, race-free); BMI, body mass index; AUDIT, Alcohol Use Disorders Identification Test. $\rho$, partial Spearman rank correlation coefficient between the biomarker and eGFR, both on their original measurement scale, conditioned on BMI, hypertension (measured blood pressure $\geq$ 140/90 mmHg or current antihypertensive medication, ATC C02/C03/C07/C08/C09), type 2 diabetes, current smoking and AUDIT score, and additionally on sex in the pooled (All) columns. q, Benjamini–Hochberg false discovery rate across the 14 biomarkers within each stratum. The number of participants is given in each column-group header. HOMA2-IR and HOMA2-S are reciprocals of one another, so their coefficients are mirror images.

### ***Appendix 5: Marker × sex interaction in the association of metabolic and inflammatory variables with eGFR.***

| Domain | Marker | Interaction β (95% CI) | p |
|---|---|---|---|
| Metabolic | HOMA2-B | 0.39 (−1.60 to 2.38) | 0.700 |
| | HOMA2-S | −1.02 (−3.03 to 0.99) | 0.321 |
| | HOMA2-IR | 1.02 (−0.99 to 3.03) | 0.320 |
| | Matsuda index | −1.48 (−3.47 to 0.52) | 0.147 |
| Inflammatory | Resistin | 0.53 (−1.38 to 2.43) | 0.586 |
| | Leptin | 0.07 (−2.30 to 2.45) | 0.951 |
| | Adiponectin | 0.22 (−2.05 to 2.48) | 0.850 |
| | Progranulin | 0.89 (−1.08 to 2.87) | 0.375 |
| | YKL-40 | 0.05 (−1.98 to 2.09) | 0.958 |
| | MCP-1 | −0.46 (−2.45 to 1.53) | 0.651 |
| | IL-8 | 0.61 (−1.38 to 2.61) | 0.545 |
| | IL-1ra | 0.26 (−1.73 to 2.26) | 0.796 |
| | IL-6 | 0.19 (−1.81 to 2.20) | 0.849 |
| | hs-CRP | 0.98 (−1.04 to 2.99) | 0.341 |

*Note.* eGFR, estimated glomerular filtration rate (CKD-EPI 2021 creatinine equation, race-free); BMI, body mass index; AUDIT, Alcohol Use Disorders Identification Test; CI, confidence interval; SD, standard deviation. Values are the marker × sex interaction coefficient with 95% CI from a linear regression of eGFR on the natural-log-transformed biomarker, sex, their product term, BMI, hypertension (measured blood pressure ≥ 140/90 mmHg or current antihypertensive medication, ATC C02/C03/C07/C08/C09), type 2 diabetes, current smoking and AUDIT score, fitted once per marker on the pooled complete-case sample. The marker is standardised to one pooled-sample SD of the log-marker, so the coefficient is the difference between women and men in the change in eGFR (mL/min/1.73 $m^2$) per 1 SD higher log-marker, with men as the reference. p, two-sided t-test of the interaction term. No marker × sex interaction reached $p < 0.05$. $n = 528$. HOMA2-IR and HOMA2-S are reciprocals of one another.
